# Genetic determinants of fetal hemoglobin in a Brazilian sickle cell disease cohort with and without hydroxyurea treatment

**DOI:** 10.64898/2026.12.21.26371127

**Authors:** Fang Fang, Eric J. Earley, Carla Dinardo, Shannon Kelly, Brian Custer, André Rolim Belisário, Paula Loureiro, Cláudia Máximo, Ester Sabino, Michael Busch, Grier P. Page, International Component of the NHLBI Recipient Epidemiology and Donor Evaluation Study (REDS-III)

## Abstract

Fetal hemoglobin (HbF) is an important modifier of sickle cell disease (SCD) severity and is increased by hydroxyurea (HU), although HbF levels vary substantially among individuals. Genetic variants at BCL11A, HBS1L-MYB, and the HBB gene cluster are well-established determinants of HbF, but less is known about whether genetic associations with HbF differ according to HU treatment, particularly in admixed populations.

We conducted a genome-wide association study of HbF in 1,375 participants aged ≥5 years from the REDS-III Brazil Sickle Cell Disease Cohort, including 606 participants receiving HU and 769 not receiving HU at the time of HbF measurement. Association analyses were performed in the overall cohort and separately according to HU treatment status, and SNP-by-HU interaction analyses were used to evaluate evidence of treatment-dependent genetic associations. Among 168 participants with HbF measurements before and after initiation of HU, we additionally examined associations with within-person change in HbF. Polygenic scores were constructed in a training subset (three-quarters of participants) and evaluated in a withheld testing subset (one-quarter), overall and stratified by HU treatment status.

We replicated the established *BCL11A*, *HBS1L-MYB*, and *HBB* loci in the overall cohort. Associations at these loci were strongest among participants not receiving HU, whereas effect estimates for some loci were smaller among HU-treated participants. Several additional loci reached or approached genome-wide significance in HU-stratified analyses, including a chromosome 16 locus near *TMC5*, although these findings require independent replication. The chromosome 16 variant rs7195295 was also associated with change in HbF among participants with measurements before and after HU initiation. In the withheld testing subset, polygenic scores explained more variation in HbF among participants not receiving HU than among HU-treated participants.

These findings confirm established genetic determinants of HbF in an admixed Brazilian SCD population and suggest that genetic association patterns differ according to HU treatment status. Because HbF measured during HU therapy reflects both underlying HbF regulation and treatment-related factors, genetic studies of HbF should account carefully for treatment exposure. Larger longitudinal pharmacogenomic studies with detailed HU exposure and independent replication are needed to determine whether the treatment-associated loci identified here modify HbF response to HU.

## Introduction

Sickle cell disease (SCD) is among the most common and debilitating monogenic disorders,[1, 2] affecting over 300,000 children born per year worldwide.[3] SCD causes episodes of acute pain and progressive organ failure and results in high morbidity and often early mortality.[4] Although the genetic cause of the disease is simple—a point mutation in the *HBB* gene leading to polymerization of hemoglobin S (HbS) and erythrocyte sickling—the pathophysiology is more complex, resulting in a systemic disease that has a heterogeneous manifestation and complications which are unpredictable.[5]

Elevated fetal hemoglobin (HbF) is one of the most important modifiers of SCD[6] and high levels of HbF predict increased lifespan,[7] reduced chronic pain,[5] and fewer leg ulcers.[8] HbF is produced during fetal life, gradually switches off after birth, and declines to approximately 1%-2% of total hemoglobin production by 10 months after birth with continued reduction with age. However, higher levels of HbF in childhood and adulthood are associated with improved SCD outcomes. Hydroxyurea (HU), one of the few approved pharmacotherapies available for SCD, promotes increases in HbF.[9] However, the increase in HbF levels induced by HU is variable among treated individuals.[4, 10] Some studies have suggested that variability in HbF response to HU appears to be driven in large part by genetic factors.[10, 11] Candidate gene studies show that those who have higher baseline HbF levels tend to respond better to HU treatment,[11, 12] and genes influencing HU metabolism also appear to affect HU response.[13] However, there is no systematic screening of the genetic variants contributing to the response to HU. Discovering additional biomarkers that predict HbF levels in SCD individuals could help with risk stratification, provide early diagnosis for complications, uncover new therapeutic targets, and predict possible response to HU treatment.

Several studies have already been performed regarding the genetic determinants of innate HbF levels. Genetic factors influence HbF level[14] past early childhood with broad sense heritability as high as 0.89.[15] Previous candidate genes, quantitative trait locus, and genome-wide association studies (GWAS) have uncovered three major loci driving HbF levels: *BCL11A* on chromosome 2p, the *HBS1L-MYB* intergenic region (HMIP) on chromosome 6q, and *HBB* gene cluster on chromosome 11p.[16–24] These loci appear to explain up to 44% of the observed variation in HbF levels in the study populations.[16] Thus, there is a substantial proportion of heritable variation remaining to be explained. Confirmatory genetic studies have relied on the findings from these GWAS.[22, 24, 25] Besides these three loci affecting baseline HbF levels, 23 genes have been reported to affect HU-induced HbF levels.[11] A recent multi-ancestry GWAS of HbF levels in 28,279 individuals, including participants from the REDS-III Brazil SCD cohort, identified 91 conditionally independent associations across 12 genomic regions and implicated the BACH2–NRF2 axis in γ-globin activation.[26] Large pooled analyses of this kind maximize power for locus discovery and mechanism, but they are not designed to ask whether genetic associations with HbF differ according to HU treatment, which matters because HU is the most widely used HbF-inducing therapy in SCD. The REDS-III Brazil cohort, in which HU status was recorded at each HbF measurement and a subset of participants had HbF measured before and after HU initiation, allows this question to be examined directly in an admixed population.

Until recently, most studies of HbF in individuals with SCD have been conducted in North American populations, and it is not clear whether there is genetic heterogeneity for HbF regulation in populations of different ancestry. Brazil has the second highest rate of newborns with sickle cell anemia per year in the Western Hemisphere,[27] and recent work has shown substantially different admixture between U.S. and Brazil SCD patients.[28]

The Recipient Epidemiology and Donor Evaluation Study-III (REDS-III) Brazil Sickle Cell Disease Cohort includes SCD adults and children enrolled from six sites in four states in Brazil starting in 2013. The cohort was followed longitudinally with extensive clinical data including HbF levels, data regarding HU treatment, and genome-wide genetic data.

We performed a GWAS of HbF levels within the REDS-III Brazil participants[29] to evaluate genetic determinants of HbF in an admixed Brazilian population and to determine whether genetic association patterns differed according to HU treatment status. We first evaluated HbF in the overall cohort and then performed analyses stratified by HU treatment, together with genome-wide SNP-by-HU interaction analyses. In a subset of participants with HbF measurements before and after HU initiation, we additionally examined whether selected variants were associated with within-person change in HbF. These analyses allowed us to distinguish genetic associations with HbF in untreated individuals from associations observed in the setting of HU therapy, while recognizing that HU treatment status alone does not provide a direct measure of pharmacologic response.

## Methods

### Study population

This Brazilian SCD cohort was established within the REDS-III program to investigate SCD pathogenesis and biological response to transfusion.[29] The design of the REDS-III SCD cohort has been described elsewhere.[29] Briefly, potential SCD participants were randomly selected from six Brazilian centers and recruited from 2013 to 2015 during routine medical care visits. The random selection was designed to select participants in proportion to the age, gender, and SCD genotypes of the patient population at each Brazilian center. Written informed consent in Portuguese was obtained from all patients, and the study was approved by the Institutional Review Boards (IRB) at all participating institutions, as well as the IRB at the University of California San Francisco and the IRB of the data coordinating center, RTI.

Whole blood samples were collected, an interview conducted, and an extensive medical record review performed. The participants had up to two follow-up visits approximately annually after enrollment to collect updated clinical and treatment data. A total of 2,793 participants were genotyped using a customized Transfusion Medicine Array (TM-Array).[30] Within the cohort, 1,763 participants had HbF measurements within the study period, which included the year prior to enrollment through the last follow-up visits. Because HbF levels stabilize at approximately 5 years old, we restricted this analysis to participants age 5 and above.[21] The final informative sample size was 1,375. Fig 1 shows the flow of the sample selection in this study.

**Figure 1.**
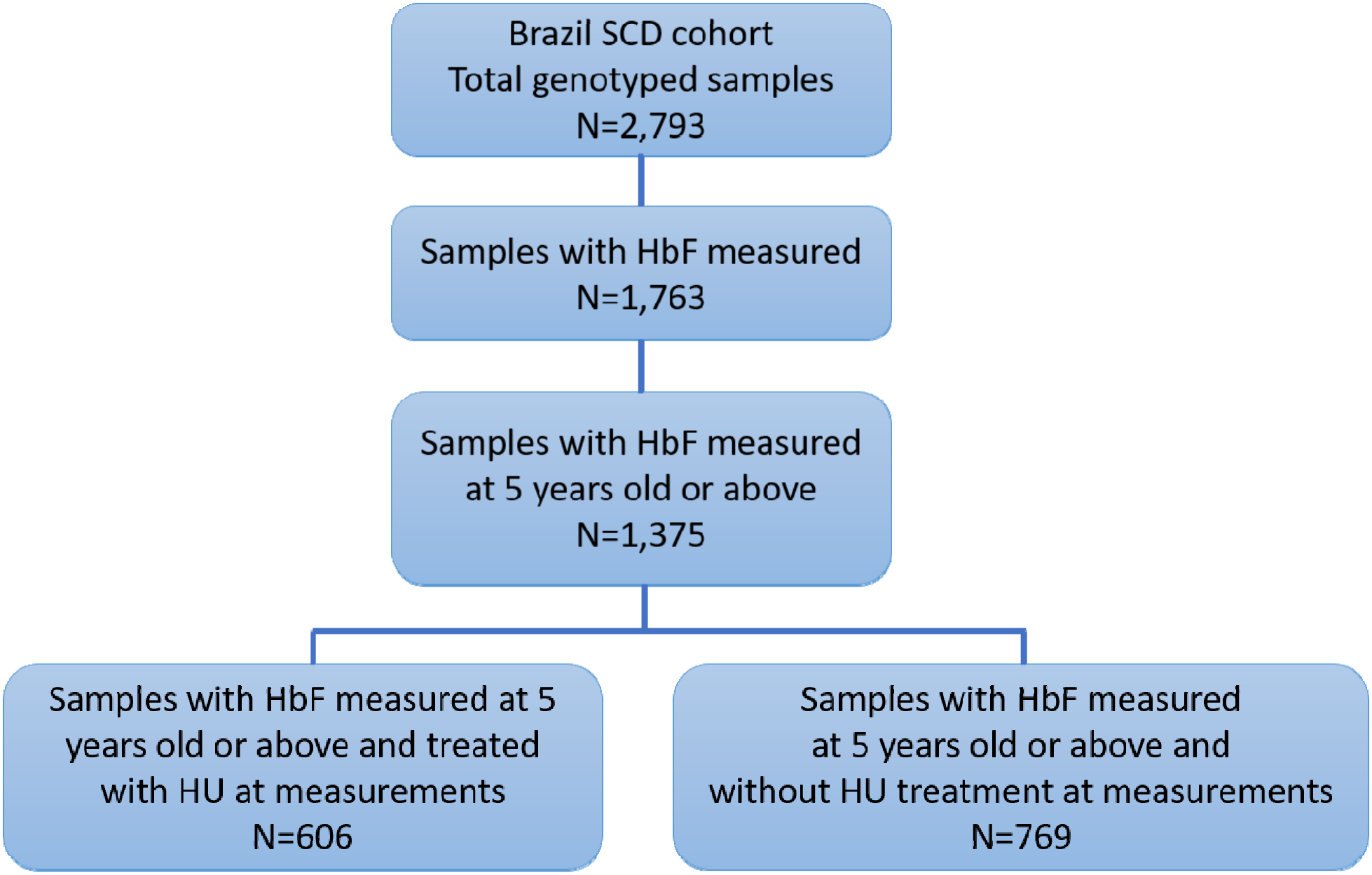
A flow chart diagram showing the flow of sample selections and usage in this study. The REDS-III Brazil SCD cohort has 2,793 genotyped participants, of whom 1,763 had HbF measurements; 1,375 samples aged >= 5 with HbF measurements were analyzed. Within them, 606 are under HU treatment, and 769 are not receiving HU. There are three visits in current cohort: enrollment, follow-up1, and follow-up2, and 168 samples with both pre-HU treatment data (red) and post-HU treatment data (green). The change of HbF was defined as the first HbF levels measured post-HU minus the last HbF levels measured pre-HU treatment.

To determine treatment with HU, participants were asked during the interview if they were currently treated with HU and medical records were reviewed to confirm treatment. However, we do not have HU dosage information, nor were we able to determine whether the participant achieved maximum tolerated dose for HU[31] or had side effects from HU.

Because some participants started or stopped HU during the 4 years of study follow-up, we had HbF levels pre- and post-HU treatment in some participants (n = 168) (Fig 1). In the GWAS analyses, we used one HbF measurement per participant, namely the baseline HbF measurement together with the participant’s HU status at that time. For the 168 participants with pre- and post-HU measurements, the baseline measure was obtained when they were not taking HU. In the analysis of change in HbF in response to HU, we compared the HbF levels on the last measurement not on HU to the first HbF measure after starting HU. The gap between the measures ranged from 18 to 48 months.

### Fetal hemoglobin measurement

Percentage of HbF was measured using High-Performance Liquid Chromatography as part of clinical care in the participating centers. The HbF values were abstracted from the participants’ medical records. The researchers were instructed to select the most recent HbF value in each year of follow-up and to indicate if the measurement was performed while the participant was treated with HU or not. Only measurements taken in the steady state (no recent acute illness) were abstracted. HbF levels are measured as percentage of total hemoglobin (range 0%-100%). Subjects were not excluded based on HbF level.

### Genotyping array, quality control, and preprocessing

DNA extracted from blood samples was assayed by the TM-Array.[30] In total, 879,347 SNPs were genotyped.

Quality control was performed for genotyped data using PLINK[32] to eliminate potential biases. Samples failing sex check or with more than 3% missing data were excluded. SNPs with missing rate higher than 3% or that failed Hardy-Weinberg Equilibrium check (P<1e-4) were excluded from the study.

Principal component analysis was conducted to infer the population structure based on the genetic data using PC-AiR,[33] which considers the relatedness within samples. With the 1000 Genomes Phase 3 population data as reference, the Brazil SCD participants ranged between the European and African populations in the plot of the first and second principal components (S1 Fig). We included the top 10 principal components in our association tests to adjust for population stratification.

To increase the detection power for association studies, we performed two-step imputation to infer ungenotyped variants. The first step, prephasing, was conducted to estimate the haplotypes using SHAPE-IT.[34] The second step was done by IMPUTE2[35] to impute the phased genotypes of all samples using the 1000 Genomes Phase 3 reference panel. During imputation, each chromosome was split into 2Mb chunks with 1Mb flanking region in each end to lower the memory requirement and achieve faster speed. Variants with low imputation quality (Info < 0.3) were filtered.[36]

### Statistical analysis

The distribution of HbF levels was skewed, thus log-transformation was applied to approximate the normal distribution. The GWAS for baseline HbF levels (one measurement per participant, aligned with HU status at baseline) was conducted with a linear mixed model using GEMMA[37] to account for relatedness among subjects. Besides the top 10 principal components, we also adjusted for sex (binary), HU treatment (binary), chronic transfusion treatment (binary), and SCD genotypes (SS, SC, Sβ^0^, or Sβ^+^thalassemia) in the association test. Our previous work identified a subset of participants with Sβ^+^ thalassemia who carry mutations resulting in a more severe phenotype, including minimal HbA production and more frequent complications.[38] These participants were grouped with HbSS and Sβ^0^ participants into the most severe category. Participants were categorized into three levels of severity based on SCD genotype: (1 – high severity) homozygous HbSS (SS), Sickle Beta^0^-Thalassemia (Sβ^0^) and Severe Sickle β^+^ Thalassemia (Sβ^+^ severe); (2 – moderate) Hemoglobin-SC Disease (SC); and (3 – low severity) Sickle β^+^ Thalassemia (Sβ^+^). To identify independent genetic variants in each significant locus, conditional regression analysis was performed on SNPs. The genome-wide significance threshold was set at *P* < 5 × 10^−8^.

To examine whether genetic associations differed by HU treatment, we repeated the GWAS separately among participants receiving HU (n = 606) and participants not receiving HU (n = 769) at the baseline HbF measurement, using the same linear mixed model and covariates as the primary analysis (HU treatment was not included as a covariate within strata because it was constant within each stratum).

In addition to GWAS, we also interrogated whether genetic associations with HbF differed by HU treatment status by conducting genome-wide SNP-by-HU interaction analysis. The software GEMMA fitted linear mixed-model controlling the marginal effects of the SNP and HU treatment while testing the interaction effect that is the product of the two variables.

We compared the HbF levels pre- and post-HU treatment in participants with both measurements. For each SNP identified in GWAS, the participants were grouped into two classes: minor allele carriers and not. Within each group, the HbF levels pre- and post-HU treatments were compared using Kruskal-Wallis test. Then a linear regression was conducted for the change of HbF levels induced by HU treatment (ΔHbF) and adjusted for age and sex to test the effects of SNPs for HU treatment efficiency. ΔHbF was defined as the change in HbF from baseline to post-HU treatment measurements.

We also examined genes previously reported to influence HbF response to HU in candidate-gene studies,[11, 13, 39] using the HU-stratified GWAS results. Associations with *P* < 0.001 were considered nominally significant. Because many genes and variants were tested, these analyses were considered exploratory.

A polygenic risk score (PRS) model for HbF was constructed based on GWAS with three-quarters of the samples as the training set and was evaluated in the withheld testing set with the remaining one-quarter samples using the PRSice software.[40] Using the summary statistics from the training set, SNPs with *P*-value below a threshold *p_T_* were clumped together in each linkage disequilibrium (LD) block (250 kb) and represented by the leading SNPs (lowest *P*-value). The effect sizes of the leading SNPs were summed up as the PRS for each sample in the withheld testing set, and then the variance of the HbF levels in the testing set explained by the PRS was assessed by the Nagelkerke’s *R*^2^ value. PRSice can test a series of *P*-value thresholds (e.g., *p_T_* = 5 × 10^−8^, 5 × 10^−5^, 0.0001, 0.0002, …, 0.05, …, 0.5,1) and the best-fit model with the largest Nagelkerke’s *R*^2^ value was selected.

When considering the existence of a long-distance LD between the SNP rs7195295 and the SNP from *HBA* on chromosome 16, we designed a permutation test as follows: (1) randomly select SNP1 from chromosome 16 with MAF >= 0.01; (2) randomly select SNP2 with the distance to SNP1 between 15Mbp and 25Mbp from chr16 with MAF >= 0.01; (3) calculate the D’ between SNP1 and SNP2; (4) repeat steps 1-3 1,000 times; and (5) calculate the probability that the D’ exceeds 0.46.

## Results

### Sample characteristics

Among 2,793 genotyped participants in the REDS-III Brazil SCD cohort, 1,375 participants aged ≥5 years had HbF measurements available for the present analysis. The analytic sample included 644 males (46.8%) and 731 females (53.2%), with a mean age of 20.65 years (SD 13.20; median 16.30; range 5.00–77.11). Most participants had HbSS, HbSβ^0^, or severe HbSβ^+^ disease (82.4%), whereas 16.3% had HbSC and 1.3% had other HbSβ^+^ disease.

At the baseline HbF measurement used in the primary analysis, 606 participants (44.1%) were receiving HU and 769 (55.9%) were not receiving HU. Mean HbF was higher among participants receiving HU than among those not receiving HU (13.95% versus 7.08%). A total of 239 participants (17.4%) were receiving chronic transfusion therapy (Table 1).

**Table 1.** Demographic and clinical characteristics of the REDS-III Brazil subjects used in HbF analyses.

| **Trait** |  | **No. Samples** | **HbF (%)<br>mean±SD** |
|---|---|---|---|
| **Sex** | Male | 644 (46.8%) | 9.57±8.79 |
|  | Female | 731 (53.2%) | 10.58±9.54 |
| **Sickle disease type** | Hb SS/Sβ0/Sβ+ severe | 1,133 (82.4%) | 11.48±9.45 |
|  | Hb SC | 224 (16.3%) | 3.59±3.36 |
|  | Hb Sβ+ | 18 (1.3%) | 4.76±5.80 |
| **Hydroxyurea treatment** | No | 769 (55.9%) | 7.08±7.01 |
|  | Yes | 606 (44.1%) | 13.95±10.17 |
| **Chronic transfusion treatment** | No | 1,136 (82.6%) | 11.28±9.44 |
|  | Yes | 239 (17.4%) | 4.53±5.11 |
| **Total** |  | 1,375 | 10.11±9.20 |

### GWAS results for HbF

A GWAS was performed on log-transformed baseline HbF levels (one measurement per participant, aligned with HU status at baseline) with a linear mixed model. The Q-Q plot of the observed versus expected P-values of SNPs is shown in Figure 2B with the genomic control *λ* = 1.009, indicating no genome-wide inflation. The Manhattan plot in Figure 2A summarizes the association results, with the genome-wide significance threshold set at *p* < 5 × 10^−8^. We observed replication of three loci previously reported: *BCL11A* on chromosome 2p (rs1427407_T, beta=0.27, P=1.27E-18), the *HBS1L-MYB* region on chromosome 6q (rs9402686_G, beta=−0.28, P=4.31E-12), and *HBB* gene cluster on chromosome 11p (rs7116675_A, beta=0.21, P=2.51E-12) (Table 2). The cluster of significant SNPs on chromosome 11 are in high LD with each other, while the *BCL11A* locus shows two LD blocks, and *HBS1L-MYB* locus contains three LD blocks (Supplemental Figure S2). To further investigate the relationships among SNPs within the latter two loci, step-wise conditional regression was performed by including the most significant SNP in the model and then retesting other loci. Based on conditional regression, we identified two independent significant SNPs, rs1427407 and rs7606173, at *BCL11A* locus (Supplemental Table S1) and three independent significant SNPs (rs9402686, rs7775698, and rs6569992) at *HBS1L-MYB* locus (Supplemental Table S2). Additionally, we identified two additional loci with genome-wide significance on chromosome 16 (rs7195295_A, beta=0.25, P=1.53E-09) and 4 (rs70954078_TGG, beta=−0.41, P=3.65E-08) (Table 2; Supplemental Figure S3).

**Figure 2.**
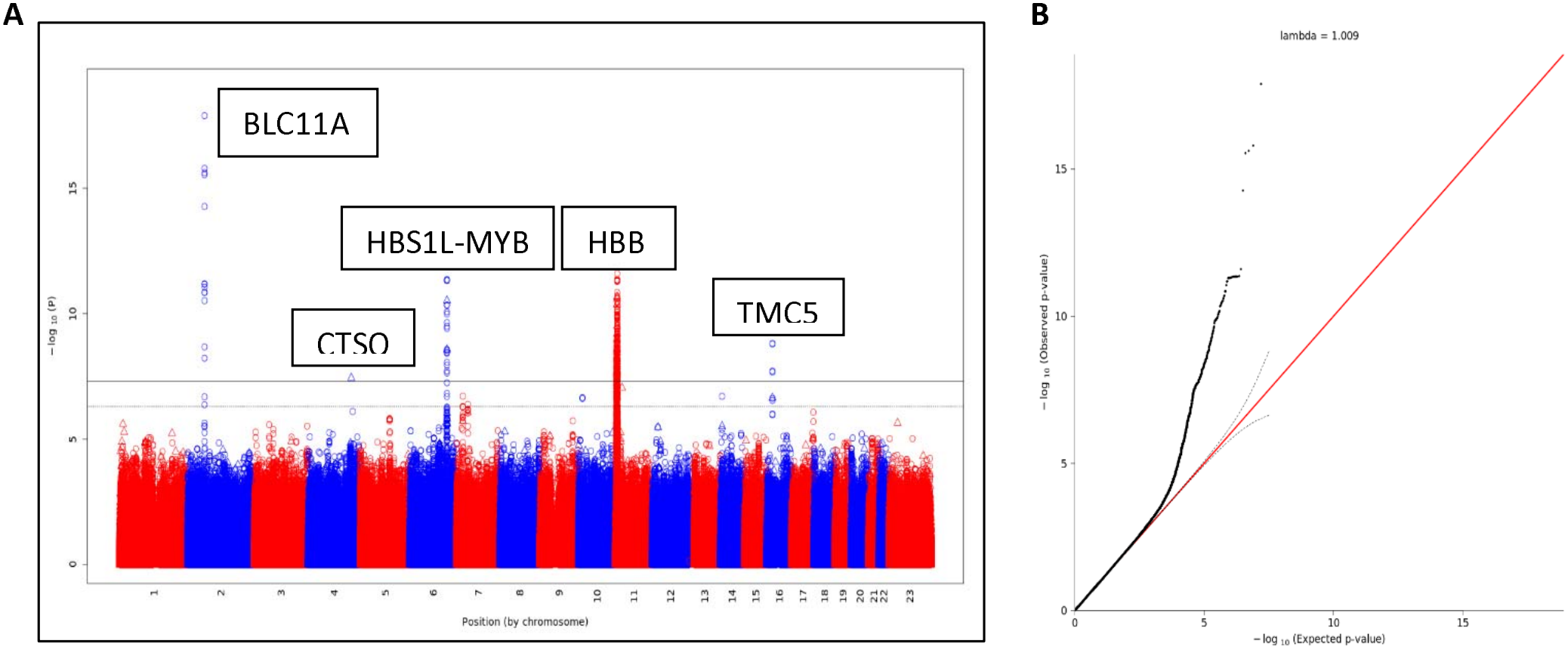
GWAS for log-transformed HbF levels in 1,375 SCD samples in Brazil SCD cohort using linear mixed model. (**A**) Manhattan plot showing the −*log*_10_*P* values from GWAS against the position on each chromosome. The solid horizontal line indicates the genome-wide significance level at 5 × 10^−8^. The gene names around the locus above genome-wide significance were labeled in the box. (**B**) QQ plot of the observed and expected *p*-values.

**Table 2.** Top loci with genome-wide significance in REDS-III Brazilian SCD data associated with HbF levels in all subjects.

| **Gene** | **Chromosome** | **Top SNP** |  |  |  |  |  |  |
|  |  | **rsID** | **A1** | **A2** | **AF(A1)** | **β-value (A1)** | **SE** | **P-value** |
|---|---|---|---|---|---|---|---|---|
| BCL11A | 2 | rs1427407 | T | G | 0.23 | 0.27 | 0.03 | 1.27E-18 |
| HBS1L-MYB | 6 | rs9402686 | G | A | 0.88 | -0.28 | 0.04 | 4.31E-12 |
| HBB | 11 | rs7116675 | A | G | 0.29 | 0.21 | 0.03 | 2.51E-12 |
| CLEC19A-TMC5 | 16 | rs7195295 | A | T | 0.88 | 0.25 | 0.04 | 1.53E-09 |
| CTSO | 4 | rs70954078 | TGG | T | 0.035 | -0.41 | 0.074 | 3.65E-08 |

### Interaction of HbF with hydroxyurea treatment in SCD individuals

We next performed GWAS separately among the 606 participants receiving HU and the 769 participants not receiving HU.

The established *BCL11A*, *HBS1L-MYB* and the *HBB* loci showed the strongest associations with HbF among participants not receiving HU (Fig 3; Table 3). For rs1427407 at *BCL11A*, the estimated effect was β=0.33 among participants not receiving HU compared with β=0.20 among HU-treated participants. Similarly, the estimated effect of rs9402686 at *HBS1L-MYB* was −0.32 among untreated participants and −0.20 among HU-treated participants. In contrast, the estimated effect of rs7116675 in the *HBB* region was similar in the two groups (β=0.21 in both strata), although statistical significance differed because of differences in precision and sample size.

**Figure 3.**
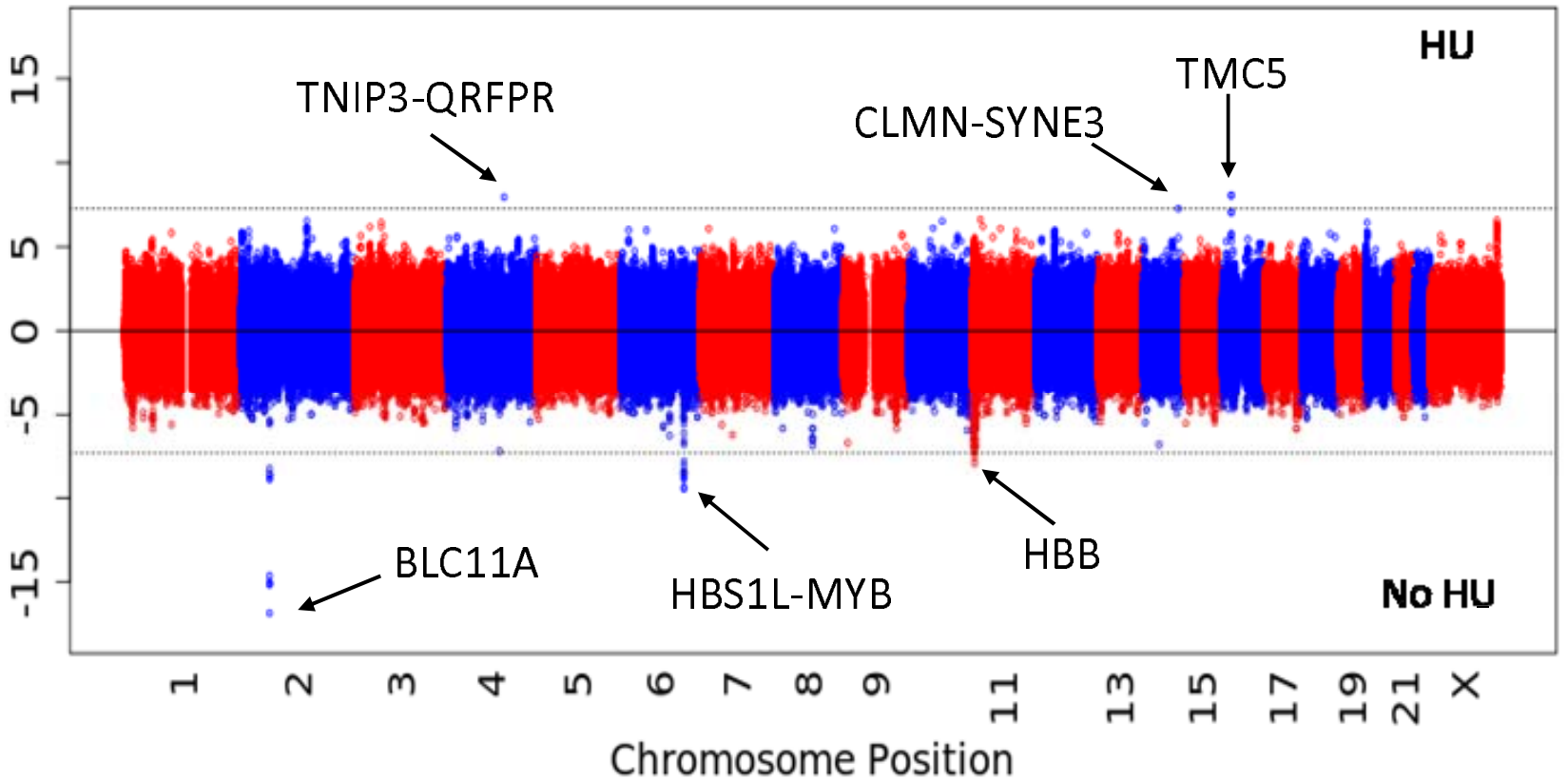
Manhattan plots for GWAS stratified by hydroxyurea (HU) treatment. The upper half is for GWAS for HbF levels in SCD samples with HU treatment; and the lower half is for GWAS for HbF levels in SCD samples not receiving HU. The black arrows point out the genome-wide significant SNPs in each analysis.

**Table 3.** Top SNPs from HU-stratified and SNP-by-HU interaction analyses.

| **rsID** | **Gene** | **Chr** | **A1** | **A2** | **AF (A1)** | **HU (n=606)** |  | **No HU (n=769)** |  | **SNP x HU\***<br>**N=1375** | **ΔHbF §**<br>**N=168** |
|  |  |  |  |  |  | **β-value (A1)** | **P-value** | **β-value (A1)** | **P-value** | **P-value** | **P-value** |
|---|---|---|---|---|---|---|---|---|---|---|---|
| rs1427407 | BCL11A | 2 | T | G | 0.23 | 0.20 | **6.16E-5** | 0.33 | **1.45E-17** | 0.044 | 0.285 |
| rs9402686 | HBS1L-MYB | 6 | G | A | 0.88 | -0.20 | **2.46E-3** | -0.32 | **3.53E-10** | 0.10 | 0.516 |
| rs7116675 | HBB | 11 | A | G | 0.29 | 0.21 | **1.56E-5** | 0.21 | **2.92E-8** | 0.69 | 0.226 |
| rs7195295 | CLEC19A-TMC5 | 16 | A | T | 0.88 | 0.39 | **8.29E-9** | 0.19 | **2.32E-4** | 0.022 | **0.006** |
| rs111736911 | TNIP3-QRFPR | 4 | G | A | 0.99 | 1.14 | **1.06E-8** | 0.0056 | 0.97 | **1.72E-5** | 0.632 |
| rs28649984 | CLMN-SYNE3 | 14 | A | G | 0.57 | 0.50 | **5.07E-8** | -0.012 | 0.87 | **3.02E-6** | 0.833 |
| rs79510283 | SYNPR | 3 | G | A | 0.93 | 0.40 | **2.52E-6** | -0.11 | 0.082 | **2.93E-7** | 0.605 |
| rs12812268 | ITPR2 | 12 | A | G | 0.57 | 0.14 | **5.91E-4** | -0.13 | **3.29E-4** | **3.13E-7** | 0.660 |
| rs7254575 | RPL7AP69-USP29 | 19 | G | T | 0.52 | 0.15 | **1.65E-4** | -0.10 | **2.51E-3** | **3.15E-7** | 0.705 |

\* This column shows the P-value of the SNP from SNP-by-HU interaction analysis.
§ This column shows the P-value of the SNP in the linear regression for change of HbF (ΔHbF) pre- and post-HU treatment (N=168) within the same individuals.

Several additional loci showed stronger associations among HU-treated participants. The chromosome 16 variant rs7195295 near *TMC5* was associated with HbF among HU-treated participants (*β* = 0.39, *P* = 8.29 × 10^−9^) and showed a smaller association among participants not receiving HU (*β* = 0.19, *P* = 2.32 × 10^−4^). Additional genome-wide or near-genome-wide associations among HU-treated participants included rs111736911 on chromosome 4 and rs28649984 on chromosome 14 (Table 3).

Given the differences of association in the loci among participants receiving HU versus not, we performed a genome-wide SNP-by-HU interaction analysis to identify novel SNPs that were missed when considering only the genetic main effects. There were three suggestive SNPs (rs79510283, rs12812268, rs7254575) with P-values <5 × 10^−7^ in the SNP-by-HU GWAS results (Supplemental Figure S4). For all three SNPs, the effect allele was associated with HbF in opposite directions (higher HbF in one group and lower HbF in the other) among participants treated with HU versus those not treated (Table 3; Supplemental Figure S5).

We then focused on these nine SNPs (three associated in context of no HU, three in the context of HU, and three showing evidence of a SNP-by-HU interaction) and investigated their association with a change in HbF levels among the 168 individuals who had HbF measurements pre- and post-HU treatment (Table 3; Fig 4). For each SNP, all the participants were divided into minor allele carriers (heterozygotes and homozygotes of minor alleles) and non-carriers (homozygotes of major alleles). For the three SNPs (rs1427407, rs9402686, rs7116675) from *BCL11A*, *HBS1L-MYB,* and the *HBB* locus, both carriers and non-carriers show significant changes when treated with HU (P < 0.05, Kruskal-Wallis; Fig 4). For the three SNPs (rs7195295, rs111736911, rs28649984) identified in HU-treated participants, only non-carriers show significant response to HU treatment (Fig 4). For the three SNPs (rs79510283, rs12812268, rs7254575) identified by SNP-by-HU interaction analysis, significant response to HU treatment was observed in both carriers and non-carriers (Fig 4). The linear regression for the change of HbF levels induced by HU treatment only identified the SNP on chromosome 16, rs7195295, with a significant effect for the increase of HbF levels in response to HU treatment (Table 3).

**Figure 4.**
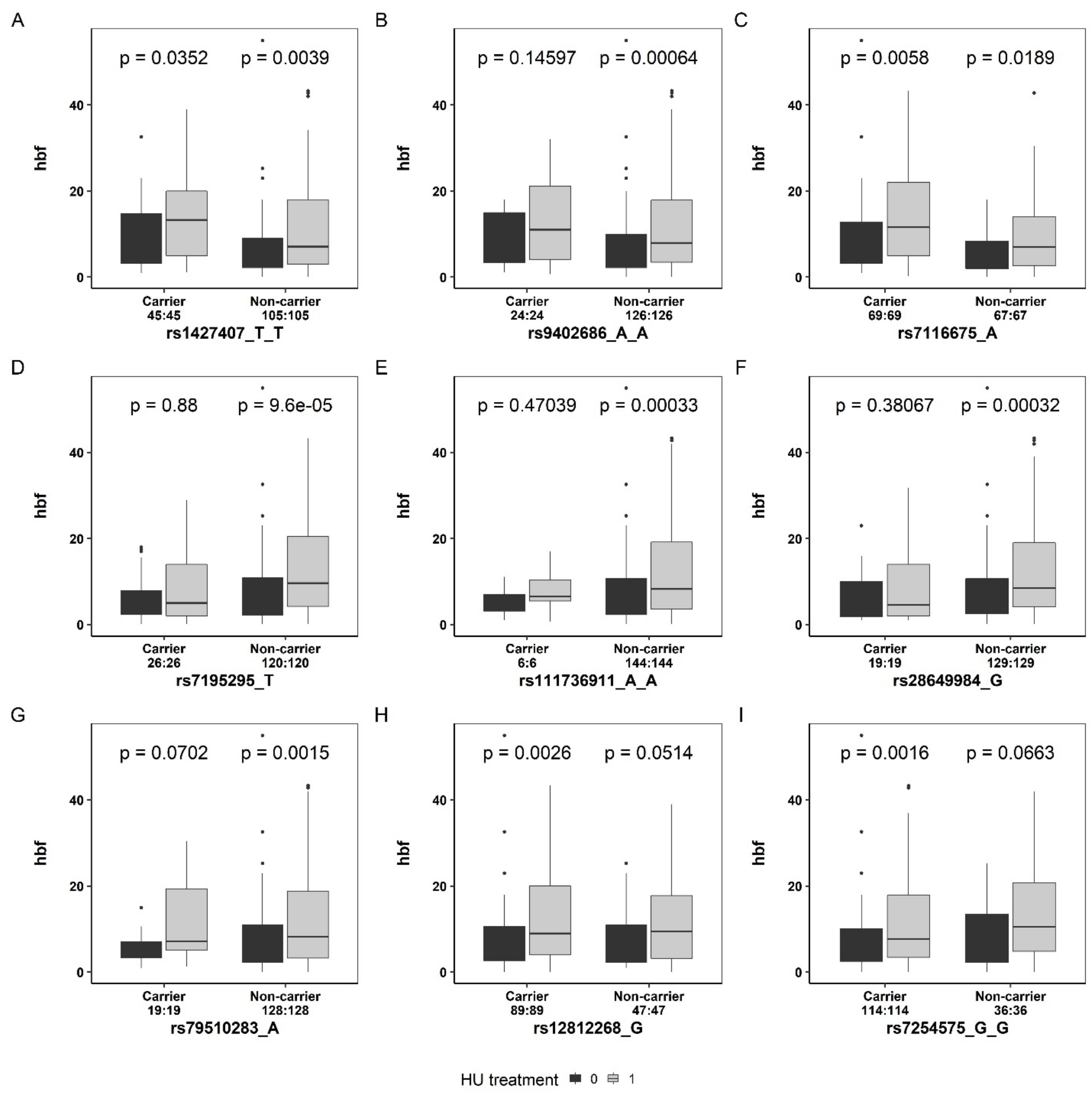
HbF levels before and after HU initiation, by genotype, among the 168 participants with paired measurements. Each panel shows one of the nine SNPs in Table 3. Participants were divided into minor allele carriers (heterozygotes and homozygotes for the minor allele) and non-carriers (homozygotes for the major allele). P-values are from Kruskal-Wallis tests comparing pre- and post-HU HbF within each genotype group. (**A**) rs1427407 at *BCL11A*; (**B**) rs9402686 at *HBS1L-MYB*; (**C**) rs7116675 at *HBB*; (**D**) rs7195295 at *TMC5*; (**E**) rs111736911 at *TNIP3-QRFPR*; (**F**) rs28649984 at *CLMN-SYNE3*; (**G**) rs79510283 at *SYNPR*; (**H**) rs12812268 at *ITPR2*; (**I**) rs7254575 at *RPL7AP69-USP29*. HbF is displayed untransformed (%), but statistical tests were performed on log-transformed HbF.

Finally, we examined all the genes and the flanking 50Kb according to the NCBI RefSeq definition of transcription start and end points that have been reported to affect HU treatment efficacy in previous studies (*ASS1, KLF10, HAO2, MAP3K5, PDE7B, TOX, NOS1, NOS2A, FLT1, ARG1, ARG2, UGT1A1, OR51B5/6, SIN3A, SALL2, SAR1A, UTB, OCTN1, CYP2C9, AQP9, MPO, CYP2E1, and GSTT1*).[11, 13, 39] From the GWAS results, *FLT1*, *GSTT1,* and *TOX* show nominal associations (*P* < 0.001) for HbF levels only in participants with HU treatment (Table 4 lists the SNPs in each gene), while the genes *OR51B5/6* show effects for HbF levels in both groups (S3 Table, which lists all SNPs within these two genes and their 50 kb flanking regions).

**Table 4.** SNPs in candidate genes previously reported to be linked to HU-associated HbF.

| **rsID** | **Gene** | **Chr** | **A1** | **Pos** | **A2** | **AF(A1)** | **HU** |  | **No HU** |  |
|  |  |  |  |  |  |  | **β-value (A1)** | **P-value** | **β-value (A1)** | **P-value** |
|---|---|---|---|---|---|---|---|---|---|---|
| rs61763577 | FLT1 | 13 | C | 28876122 | A | 0.98 | 0.49 | **2.79E-04** | -0.05 | 7.00E-01 |
| rs11354176 | FLT1 | 13 | C | 28827852 | A | 0.76 | 0.18 | **3.35E-04** | -0.02 | 6.09E-01 |
| rs71433263 | FLT1 | 13 | TC | 28857689 | T | 0.75 | 0.18 | **3.72E-04** | -0.02 | 5.82E-01 |
| rs9551455 | FLT1 | 13 | A | 28835462 | T | 0.75 | 0.18 | **3.79E-04** | -0.02 | 6.53E-01 |
| rs7330759 | FLT1 | 13 | G | 28826983 | A | 0.76 | 0.18 | **4.12E-04** | -0.02 | 5.64E-01 |
| rs3812866 | FLT1 | 13 | A | 28862066 | G | 0.75 | 0.18 | **4.27E-04** | -0.02 | 5.76E-01 |
| rs9554295 | FLT1 | 13 | A | 28832376 | G | 0.75 | 0.18 | **4.41E-04** | -0.01 | 8.23E-01 |
| rs138508066 | FLT1 | 13 | G | 28870861 | C | 0.98 | 0.48 | **4.62E-04** | -0.01 | 9.23E-01 |
| rs6490306 | FLT1 | 13 | C | 29025304 | T | 0.86 | -0.21 | **8.53E-04** | 0.02 | 6.60E-01 |
| rs7317419 | FLT1 | 13 | C | 29025559 | A | 0.82 | -0.19 | **9.24E-04** | 0.01 | 8.01E-01 |
| rs140032884 | GSTT1 | 22 | C | 24428284 | T | 0.98 | 0.53 | **2.23E-04** | 0.02 | 8.97E-01 |
| rs114087336 | GSTT1 | 22 | T | 24418491 | C | 0.98 | 0.53 | **2.33E-04** | 0.02 | 8.99E-01 |
| rs115490626 | GSTT1 | 22 | T | 24417187 | C | 0.98 | 0.52 | **2.43E-04** | 0.01 | 9.01E-01 |
| rs145825945 | GSTT1 | 22 | C | 24411667 | T | 0.98 | 0.52 | **2.68E-04** | 0.01 | 9.06E-01 |
| rs142118508 | GSTT1 | 22 | G | 24411473 | T | 0.98 | 0.52 | **2.71E-04** | 0.01 | 9.06E-01 |
| rs116201419 | GSTT1 | 22 | T | 24432081 | C | 0.98 | 0.50 | **4.80E-04** | 0.00 | 9.85E-01 |
| rs75262813 | TOX | 8 | C | 60011514 | G | 0.97 | 0.54 | **1.21E-04** | -0.04 | 6.78E-01 |
| rs142556652 | TOX | 8 | T | 60004733 | C | 0.91 | 0.26 | **5.64E-04** | -0.07 | 2.36E-01 |

### Polygenic risk scores

Using the PRS approach described in the Methods (PRSice, with three-quarters of samples for training and one-quarter for independent testing), we assessed the PRSs for HbF levels. In all SCD samples, the best-fit PRS model explained 15% of the variance in HbF at the threshold *p_T_* = 7 × 10^−7^ (eight SNPs included). The empirical *p*-value of the best-fit model was 4 × 10^−6^ (Figure 5A). Thus, the PRS based on eight SNPs was significantly related to HbF levels in all SCD samples. When stratified by HU treatment, the best-fit PRS model for samples treated with HU was achieved at the threshold *p_T_* = 6 × 10^−7^, which included 16 SNPs and explained 3% of the variance with the empirical *p*-value of 0.031 (Figure 5B). For samples with no-HU treatment, the best-fit model contained three SNPs (rs1427407 (*BCL11A*), rs9402686 (*HBS1L-MYB*), and rs7116675(*HBB*)) but explained 20% of the variance, and the empirical *p*-value of the model was 5.1 × 10^−7^ (Figure 5C).

**Figure 5.**
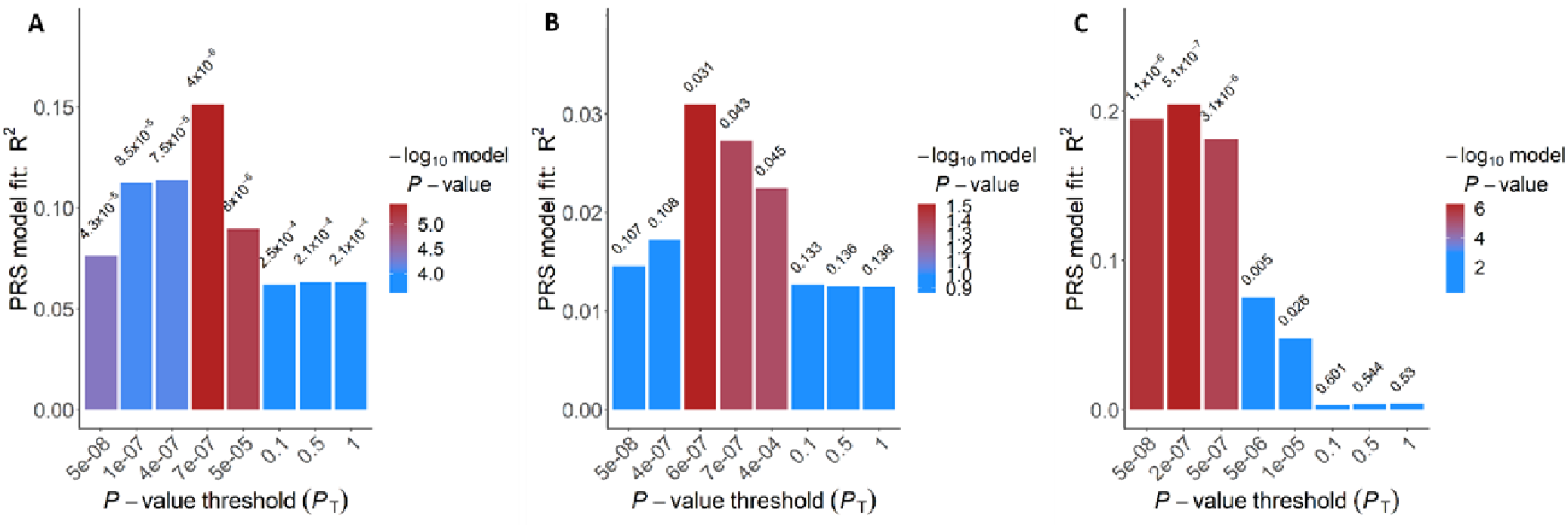
Bar plot showing the R^2^ explained with PRS models in independent testing dataset with different P value thresholds (*p_T_*) for HbF levels in (A) all samples; (B) samples with HU treatment; (C) samples with no-HU treatment.

## Discussion

In this genome-wide study of HbF in 1,375 participants from the REDS-III Brazil SCD cohort, we made three principal observations. First, we replicated the well-established associations of *BCL11A*, *HBS1L-MYB,* and the *HBB* gene cluster with HbF in an admixed Brazilian SCD population. Second, the magnitude and statistical evidence for several genetic associations differed between participants receiving and not receiving HU, emphasizing the importance of treatment exposure when defining HbF phenotypes for genetic studies. Third, exploratory analyses identified additional loci associated with HbF among HU-treated participants, including a chromosome 16 locus near TMC5, although these findings lack independent replication and should be considered hypothesis-generating.

Replication of the three major HbF loci provides an important internal validation of the study and extends previous observations to the REDS-III Brazilian SCD population. *BCL11A* showed the strongest association, consistent with its established role in developmental regulation of the fetal-to-adult hemoglobin switch. Strong associations were also observed at *HBS1L-MYB* and the β-globin gene cluster. Conditional analyses suggested multiple independently associated variants within the *BCL11A* and *HBS1L-MYB* regions. Together, these findings demonstrate that the major genetic determinants of HbF identified in other populations are also important in this admixed Brazilian SCD cohort.

An important observation was that genetic association patterns differed according to HU treatment status. Associations at *BCL11A* and *HBS1L-MYB* had smaller estimated effects among HU-treated participants, whereas the estimated effect at the *HBB* locus was similar between treatment groups despite differences in statistical significance. This is consistent with the observation that individuals who have higher baseline HbF levels tend to be associated with greater HbF response to HU treatment in some studies, although smaller studies have not consistently confirmed these associations.[41–43] These findings should not be interpreted as demonstrating that HU directly suppresses the biological effects of established HbF loci. In particular, differences in statistical significance between treatment strata do not necessarily indicate differences in genetic effect. HU-treated HbF is also a composite phenotype reflecting baseline HbF regulation together with treatment duration, dose, adherence, clinical indication, age, disease characteristics, and other factors. Nevertheless, our findings demonstrate that combining HbF measurements obtained during and outside HU treatment without accounting for treatment exposure can alter genetic association estimates and potentially obscure underlying genetic effects.

The distinction between HbF measured during HU treatment and pharmacologic response to HU is particularly important. In the present study, HU treatment status was available, but detailed information on dose, duration, adherence, and achievement of maximum tolerated dose was not consistently available. Consequently, the cross-sectional HU-stratified analyses identify genetic associations with HbF in the setting of HU treatment, rather than genetic determinants of HU response itself. Establishing pharmacogenetic effects would require longitudinal treatment data with well-characterized baseline HbF and HU exposure, ideally together with independent replication.

Among the exploratory findings, rs7195295 on chromosome 16 near *TMC5* showed genome-wide significant association with HbF among HU-treated participants and was also associated with within-person change in HbF among participants with measurements before and after HU initiation. The consistency of these observations within the REDS-III cohort makes this region of interest for future investigation. The SNP rs7195295 is on the same chromosome as the α-globin (*HBA*) gene, which has been reported to be associated with reduced response to HU.[43] The LD measure D’ between the SNP rs7195295 (19,378,761bp) and one SNP from *HBA* (224,619bp) is 0.46 (S6 Fig). Using the permutation test described in the Methods, it gives a P-value of 0.034, which indicates a possible linkage disequilibrium between the SNP rs7195295 and the gene *HBA*.

Other treatment-associated and interaction signals should be interpreted similarly. Variants on chromosomes 4 and 14 reached or approached genome-wide significance in HU-stratified analyses, and three additional loci showed suggestive SNP-by-HU interaction evidence. Some of these variants were uncommon, resulting in relatively small numbers of minor-allele carriers and potentially unstable effect estimates. None of the genome-wide interaction findings reached conventional genome-wide significance. These loci therefore provide hypotheses for future pharmacogenomic studies rather than established genetic determinants of HU-associated HbF.

We also evaluated genes previously reported in candidate-gene studies of HU treatment. Variants in *FLT1, GSTT1,* and *TOX* showed nominal associations with HbF among HU-treated participants, whereas variants in the OR51B5/6 region were associated with HbF in both treatment groups. Given the number of genes and variants evaluated, these observations should not be considered independent confirmation. In particular, the OR51B5/6 region is located near the β-globin locus and may reflect the broader genetic architecture of the established HBB/HBG region rather than an HU-specific mechanism.

Polygenic scores also performed differently according to HU treatment status. Scores derived among participants not receiving HU explained substantially more variation in HbF than scores derived among HU-treated participants. The untreated score was dominated by variants in the established *BCL11A*, *HBS1L-MYB*, and *HBB* regions, consistent with the known genetic architecture of HbF. The lower predictive performance among HU-treated participants may reflect additional variability introduced by HU dose, duration, adherence, treatment indication, and other clinical factors, as well as the smaller sample size. It should therefore not be interpreted as evidence that HU reduces HbF heritability or broadly diminishes genetic regulation of HbF.

The admixed ancestry of the REDS-III Brazil cohort is an additional strength of this study. Much of the early genetic literature on HbF was generated in North American, European, or selected African populations. Brazil has a complex history of admixture, and previous comparisons of Brazilian and U.S. SCD populations have demonstrated substantial differences in genetic ancestry. Replication of the major HbF loci in this population supports their generalizability, while the observed heterogeneity in association patterns highlights the importance of including diverse populations in genetic studies of SCD.

This study has several important limitations. First, HU treatment was not randomly assigned, therefore treated and untreated participants likely differ in disease severity, age, baseline HbF, clinical indication, adherence, and other characteristics. Consequently, cross-sectional differences in genetic associations between treatment groups cannot by themselves establish gene-by-treatment effects. Second, detailed information on HU dose, duration, adherence, and achievement of maximum tolerated dose was unavailable, limiting our ability to define pharmacologic response precisely. Third, although longitudinal HbF measurements before and after HU initiation were available for 168 participants, these individuals were part of the original cohort and therefore do not provide independent replication. Fourth, several treatment-associated variants were uncommon, resulting in relatively small numbers of minor-allele carriers and potentially unstable effect estimates. Fifth, chronic transfusion and heterogeneity in SCD genotype may influence measured HbF despite statistical adjustment. Sixth, genotype imputation was performed using the 1000 Genomes Phase 3 reference panel, and structural variation such as α-globin copy-number variation was not directly evaluated. Finally, the novel and treatment-associated loci identified in this study have not been independently replicated and should therefore be considered exploratory.

Despite these limitations, the study has several strengths, including a relatively large, multicenter Brazilian SCD cohort, genome-wide genetic data, substantial ancestral diversity, detailed clinical characterization, and availability of longitudinal HbF measurements for a subset of participants. Because the HU-treated and untreated groups were drawn from the same cohort and processed identically (genotyping, quality control, imputation, HbF abstraction, and covariate adjustment), differences between strata are less likely to reflect cross-study heterogeneity, although they remain subject to confounding by treatment indication. The strong replication of established HbF loci provides confidence in the overall genetic data and analytical framework. More broadly, the findings illustrate an important challenge for genetic studies of treatment-modifiable quantitative traits: the phenotype observed during therapy reflects both underlying biology and treatment-related variation.

In summary, this study confirms the major effects of *BCL11A*, *HBS1L-MYB,* and the *HBB* gene cluster on HbF in a large Brazilian SCD cohort and demonstrates that genetic association patterns vary according to HU treatment status. These findings emphasize that treatment exposure is an important consideration when defining HbF phenotypes for genetic studies. Exploratory analyses identified additional loci associated with HbF among HU-treated participants, including a chromosome 16 locus near *TMC5*, but these findings require independent replication before they can be considered genetic determinants of HU response. Future pharmacogenomic studies incorporating longitudinal HbF measurements together with detailed HU exposure, adherence, α-globin variation, and diverse ancestry will be important for determining whether inherited variation contributes meaningfully to interindividual differences in HbF response to HU.

## Data Availability

The data are available in dbGaP under accession phs001972.

https://www.ncbi.nlm.nih.gov/projects/gap/cgi-bin/study.cgi?study_id=phs001972.v1.p1

## Acknowledgements

This study was supported by the International Component of the NHLBI Recipient Epidemiology and Donor Evaluation Study (REDS-III). We gratefully acknowledge all of the research staff at each hemocenter in Brazil who have enrolled patients into the study and completed all study procedures. The following specific people are recognized for their commitment and contribution to this project: Fundação Pró-Sangue (São Paulo)—Alfredo Mendrone Jr., Cesar de Almeida Neto, Lígia Capuani; ITACI – Instituto de Tratamento do Câncer Infantil (São Paulo)—Roberta Carlucci, Erivanda Bezerra; Hemominas – Belo Horizonte (Minas Gerais)—Franciane Mendes de Oliveira, Valquíria Reis, Nayara Duarte, Barbara Malta; Tassila Salomon, Carolina Miranda; Hemominas; Montes Claros (Minas Gerais)—José Wilson Sales, Maria Aparecida Souza, Rodrigo Ferreira; Fundação Hemope – Recife (Pernambuco)—Aderson Araújo, Maria do Carmo Valgueir; Regina Gomes, Airly Goes Maciel, Rebeca Talamatu Dantas; Hemorio – (Rio de Janeiro)—Flávia Herculano, Ana Claudia Pereira, Ana Carla Alvarenga, Adriana Grilo, Fabiana Canedo; Instituto de Matemática e Estatística da Universidade de São Paulo - USP (São Paulo)—Pedro Losco Takecian, Rodrigo Muller de Carvalho. US Investigators: RTI International—Christopher McClure, Liliana Preiss, Don Brambilla; National Institutes of Health, National Heart, Lung, and Blood Institute—Simone A. Glynn.

## Authorship

Contribution: All authors reviewed the results and approved the manuscript. F.F., E.J.E., C.D., S.K., B.C., M.B., and G.P.P. conceived and designed the study; C.D., A.B., P.L., C.M., and E.S. recruited patients and conducted the data curation; C.D., S.K., B.C., M.B., and G.P.P. coordinated the data analysis; F.F., E.J.E., and G.P.P. performed the data analysis and served as the main authors of the manuscript; C.D., S.K., B.C., M.B., and G.P.P. provided the financial support of the study.

