## Supplemental Figures for "Genetic determinants of fetal hemoglobin in a Brazilian sickle cell disease cohort with and without hydroxyurea treatment"

**Hydroxyurea markedly affects the genetic regulation of fetal hemoglobin in a Brazilian sickle cell population**

[International Component of the NHLBI Recipient Epidemiology and Donor Evaluation Study (REDS-III)](https://pubmed.ncbi.nlm.nih.gov/?sort=date&term=International+Component+of+the+NHLBI+Recipient+Epidemiology+and+Donor+Evaluation+Study+%28REDS-III%29%5BCorporate+Author%5D)

^1^RTI International, Research Triangle Park, NC; ^2^Instituto de Medicina Tropical, University of São Paulo, Brazil ; ^3^Vitalant Research Institute (formerly Blood Systems Research Institute), San Francisco, California; ^4^Fundação HEMOMINAS, Minas Gerais, Brazil, ^5^Fundação HEMOPE, Pernambuco, Brazil, ^6^HEMORIO, Rio de Janeiro, Brazil

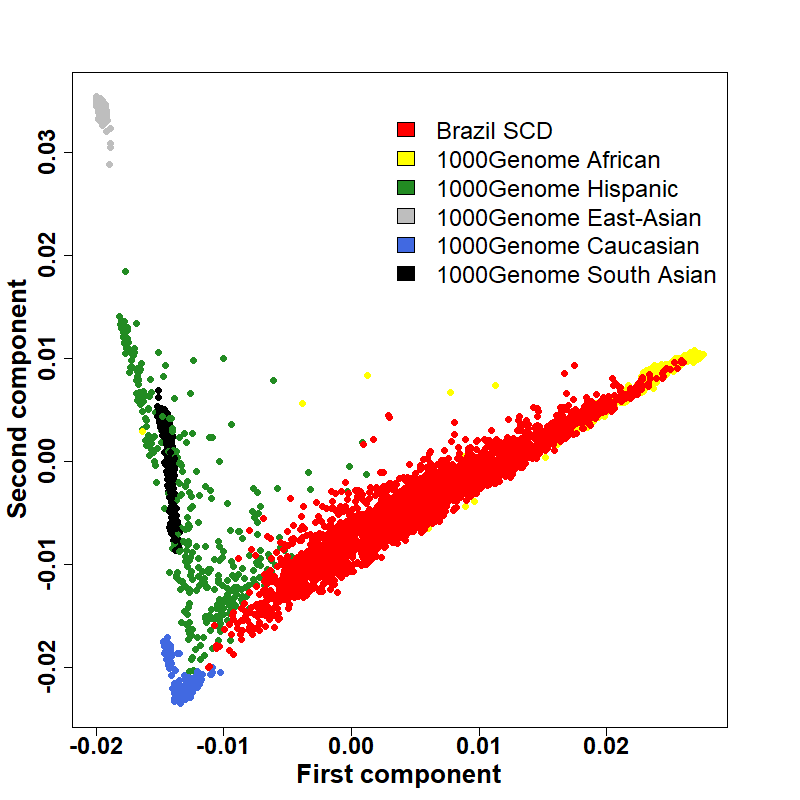

**Supplementary Figure S1.** Principal component analysis (PCA) for the Brazil SCD subjects with 1000 Genome Phase 3 population as reference.

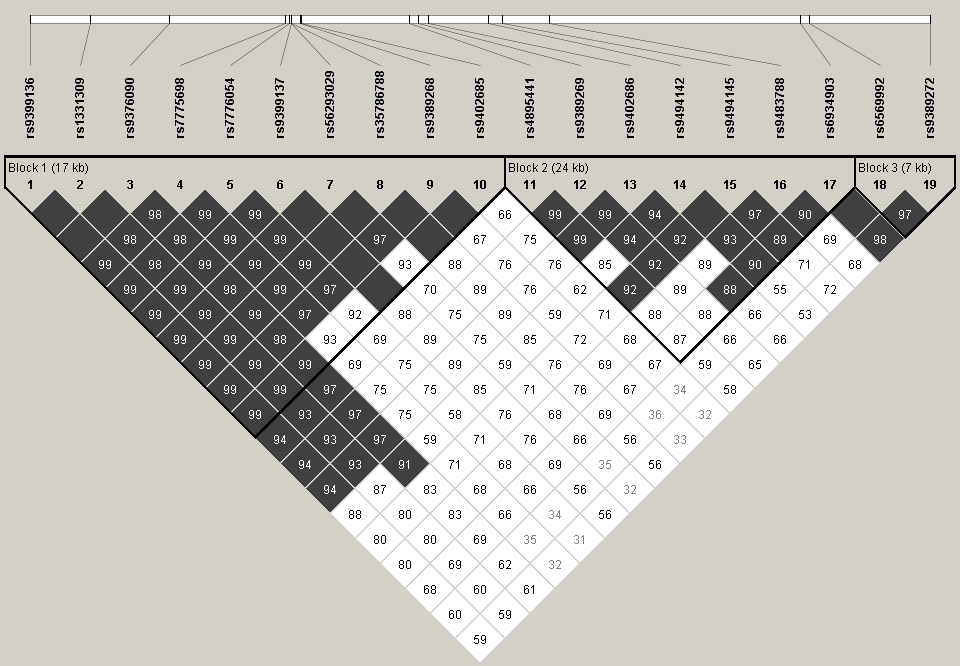

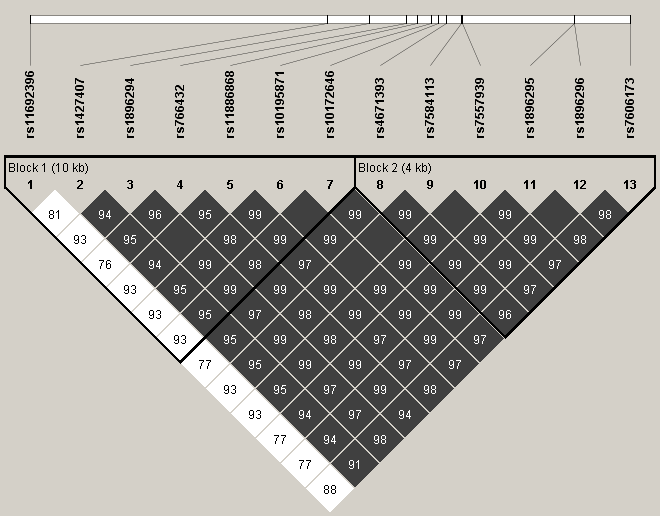

**Supplementary Figure S2.** LD plots for SNPs on chromosome 2 and 6 having significant associations with HbF in Brazil SCD cohort. LD plot was generated with the program Haploview 4.2.^1^ Each block represents the value of D’. (A) *BCL11A* on chromosome 2, with rs1427407 in block 1 and rs7606173 in block 2. (B) *HBS1L-MYB* locus on chromosome 6, with rs9402686 in block 2, rs7775698 in block 1 and rs6569992in block 3.

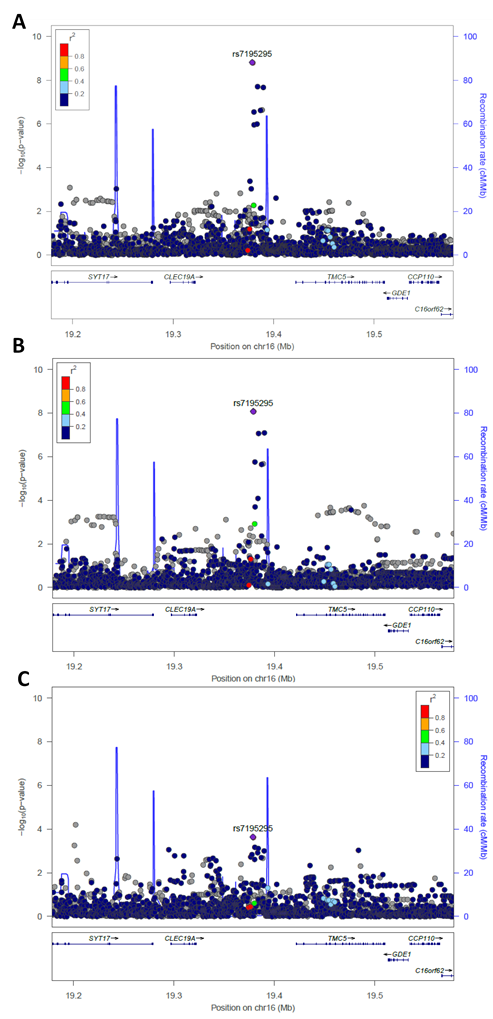

**Supplementary Figure S3.** LocusZoom plots^2^ at loci near *TMC5* on chromosome 16 in GWAS for HbF levels (A) in all SCD samples; (B) in SCD samples with HU treatment; (C) in SCD samples with no-HU treatment.

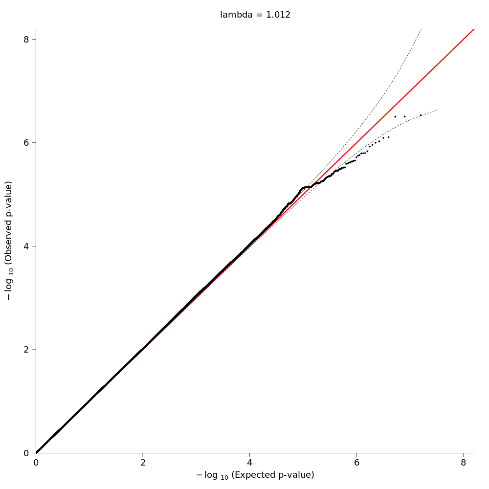

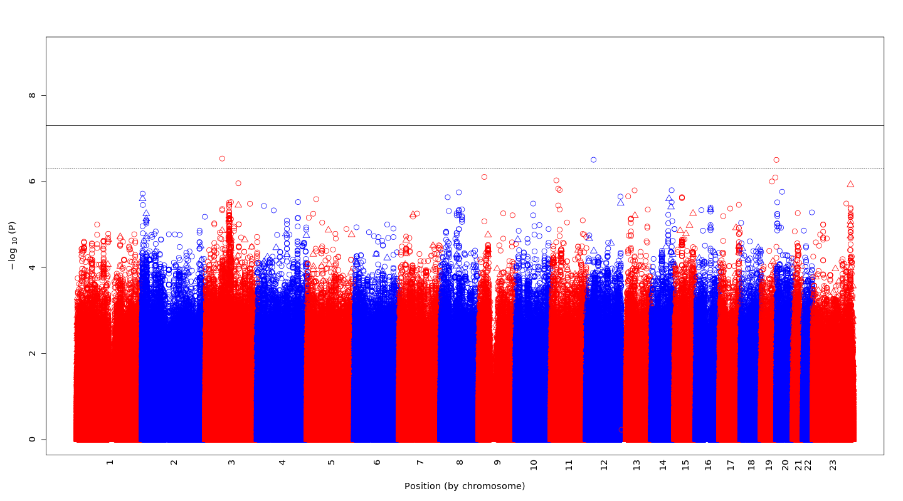

**Supplementary Figure S4.** Genome-wide SNP-by-HU interaction analysis. The Manhattan plot shows three “suggestive” loci interacted with HU with p-values<$5\times{10}^{-7}$.

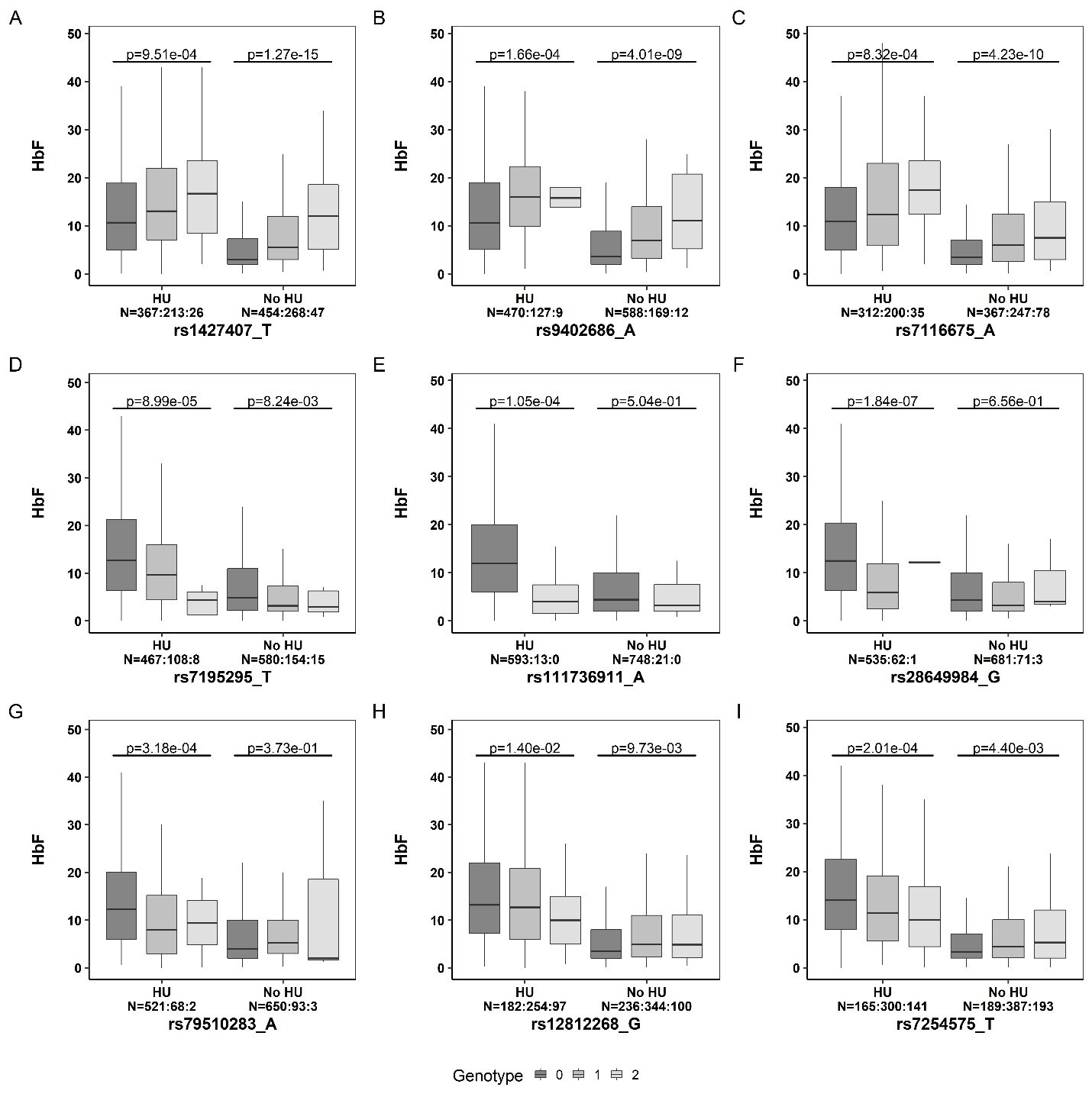

**Supplementary Figure S5.** HbF influenced by different SNP genotypes with HU and with no-HU treatment. (A) SNP rs1427407 at *BCL11A* locus. (B) SNP rs9402686 at *HBS1L-MYB* locus. (C) SNP rs7116675 at *HBB* locus. (D) SNP rs7195295 at *TMC5* locus. (E) SNP rs111736911 at *TNIP3-QRFPR* locus. (F) SNP rs28649984 at *CLMN-SYNE3* locus. (G) SNP rs79510283 at *SYNPR* locus. (H) SNP rs12812268 at *ITPR2* locus. (I) SNP rs7254575 at *RPL7AP69-USP29* locus. The 0 genotypes correspond to homozygous for the A1 allele in tables 2 and 3. Data is display unlogged, but the statistical tests are on the log (%HbF).

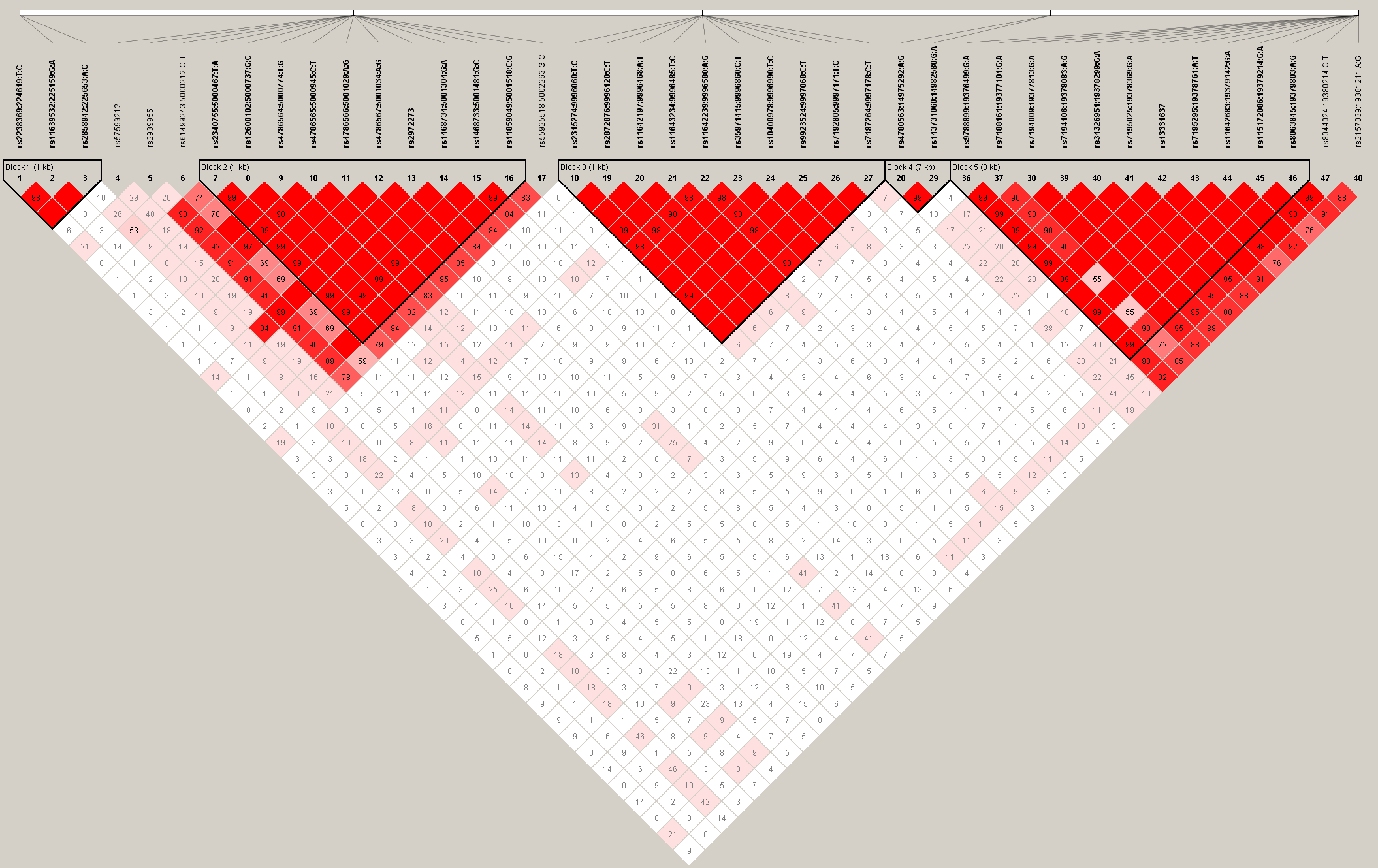

**Supplementary Figure S6.** LD between the SNP rs7195295 near the gene *TMC5* on chromosome 16 (the fifth LD block) and SNPs from Alpha-globin (*HBA*) gene on the same chromosome (the first LD block). The three LD blocks between them are evenly distributed (~5M, ~10M and ~15M). All SNPs have MAF>-0.01. The plot was generated from Haploview 4.2^1^ with the standard color scheme. The bright red stands for $D^{'}=1$ and $LOD\geq2$; blue stands for $D^{'}=1$ and $LOD<2$; white is for $D^{'}<1$ and $LOD<2$; and shaded pink/red is for $D^{'}<1$ and $LOD\geq2$. Each block represents the value of $D^{'}$, and blank blocks are with $D^{'}=1$.

Table S1. Summary of genome-wide significant SNPs and conditional regression analysis on rs1427407.

| Chr | rsID | Position | A1 | A2 | AF(A1) | β-value (A1) | SE | P-value | Conditional on rs1427407 | | |
| --- | --- | --- | --- | --- | --- | --- | --- | --- | --- | --- | --- |
|  |  |  |  |  |  |  |  |  | β-value | SE | P-value |
| 2 | rs1427407 | 60718043 | T | G | 0.23 | 0.27 | 0.030 | 1.27E-18 | -- | -- | -- |
| 2 | rs4671393 | 60720951 | A | G | 0.25 | 0.25 | 0.030 | 1.59E-16 | 0.033 | 0.066 | 0.62 |
| 2 | rs1896295 | 60724086 | T | C | 0.24 | 0.25 | 0.030 | 2.39E-16 | 0.035 | 0.065 | 0.59 |
| 2 | rs1896296 | 60724087 | G | T | 0.24 | 0.25 | 0.030 | 2.86E-16 | 0.028 | 0.065 | 0.67 |
| 2 | rs766432 | 60719970 | C | A | 0.25 | 0.24 | 0.030 | 5.34E-15 | -0.021 | 0.064 | 0.74 |
| 2 | rs7557939 | 60721347 | G | A | 0.34 | 0.19 | 0.028 | 6.48E-12 | 0.045 | 0.037 | 0.23 |
| 2 | rs7584113 | 60721311 | A | G | 0.34 | 0.19 | 0.028 | 6.64E-12 | 0.042 | 0.037 | 0.26 |
| 2 | rs11886868 | 60720246 | C | T | 0.34 | 0.19 | 0.028 | 8.77E-12 | 0.040 | 0.038 | 0.28 |
| 2 | rs10195871 | 60720589 | A | G | 0.34 | 0.19 | 0.028 | 1.42E-11 | 0.038 | 0.037 | 0.30 |
| 2 | rs10172646 | 60720757 | G | A | 0.34 | 0.19 | 0.028 | 1.42E-11 | 0.038 | 0.037 | 0.30 |
| 2 | rs1896294 | 60719074 | C | T | 0.34 | 0.19 | 0.028 | 3.02E-11 | 0.030 | 0.038 | 0.42 |
| 2 | rs11692396 | 60710738 | G | A | 0.32 | 0.17 | 0.028 | 2.11E-09 | 0.024 | 0.030 | 0.50 |
| **2** | **rs7606173** | **60725451** | **G** | **C** | **0.59** | **0.16** | **0.027** | **5.92E-09** | **0.077** | **0.027** | **0.0053** |

Table S2. Summary of genome-wide significant SNPs and conditional regression analysis on rs9402686 and rs7775698.

| Chr | rsID | Position | A1 | A2 | AF(A1) | β-value | SE | P-value | Conditional on rs9402686 | Conditional on rs9402686 and rs7775698 | | |
| --- | --- | --- | --- | --- | --- | --- | --- | --- | --- | --- | --- | --- |
|  |  |  |  |  |  |  |  |  | P-value | β-value | SE | P-value |
| 6 | rs9402686 | 135427817 | G | A | 0.88 | -0.28 | 0.040 | G | -- | -- | -- | -- |
| 6 | rs7775698 | 135418635 | C | T | 0.81 | -0.19 | 0.032 | C | 0.14 | -- | -- | -- |
| 6 | rs9494145 | 135432552 | T | C | 0.88 | -0.28 | 0.040 | T | 0.98 | -0.13 | 0.086 | 0.14 |
| 6 | rs9389269 | 135427159 | T | C | 0.88 | -0.28 | 0.040 | T | 0.074 | -0.012 | 0.47 | 0.98 |
| 6 | rs66650371 | 135418632 | TTAC | T | 0.89 | -0.28 | 0.042 | TTAC | 0.065 | -0.13 | 0.072 | 0.074 |
| 6 | rs9399137 | 135419018 | T | C | 0.89 | -0.28 | 0.042 | T | 0.065 | -0.13 | 0.072 | 0.065 |
| 6 | rs35786788 | 135419042 | G | A | 0.89 | -0.28 | 0.042 | G | 0.95 | -0.13 | 0.072 | 0.065 |
| 6 | rs4895441 | 135426573 | A | G | 0.86 | -0.24 | 0.037 | A | 0.40 | -0.0058 | 0.10 | 0.95 |
| 6 | rs9483788 | 135435501 | T | C | 0.88 | -0.26 | 0.040 | T | 0.24 | -0.067 | 0.079 | 0.40 |
| 6 | rs9376090 | 135411228 | T | C | 0.90 | -0.28 | 0.044 | T | 0.41 | -0.096 | 0.083 | 0.24 |
| 6 | rs9399136 | 135402339 | T | C | 0.90 | -0.27 | 0.043 | T | 0.37 | -0.066 | 0.080 | 0.41 |
| 6 | rs1331309 | 135406178 | T | G | 0.90 | -0.27 | 0.043 | T | 0.016 | -0.070 | 0.079 | 0.37 |
| 6 | rs56293029 | 135419039 | C | A | 0.81 | -0.19 | 0.032 | C | 0.016 | -0.093 | 0.039 | 0.016 |
| 6 | rs34778774 | 135419037 | AC | A | 0.81 | -0.19 | 0.032 | AC | **0.0081** | -0.093 | 0.039 | 0.016 |
| 6 | rs7776054 | 135418916 | A | G | 0.81 | -0.19 | 0.032 | A | **0.0096** | -0.099 | 0.038 | 0.0096 |
| 6 | rs9494142 | 135431640 | T | C | 0.84 | -0.21 | 0.035 | T | 0.93 | -0.0053 | 0.064 | 0.93 |
| 6 | rs9402685 | 135419688 | T | C | 0.77 | -0.18 | 0.031 | T | 0.015 | -0.088 | 0.036 | 0.015 |
| 6 | rs6934903 | 135451564 | T | A | 0.91 | -0.26 | 0.045 | T | 0.28 | -0.073 | 0.067 | 0.28 |
| **6** | **rs6569992** | **135452152** | **G** | **A** | **0.85** | **-0.20** | **0.036** | **G** | 0.060 | **-0.081** | **0.043** | **0.060** |
| **6** | **rs9389268** | **135419631** | **A** | **G** | **0.81** | **-0.18** | **0.033** | **A** | 0.032 | **-0.087** | **0.040** | **0.032** |
| 6 | rs9389272 | 135459837 | G | A | 0.83 | -0.19 | 0.035 | G | 0.16 | -0.059 | 0.042 | 0.16 |
